# Hypoxia–OXPHOS four-gene signature and STC1 in pheochromocytoma and paraganglioma

**DOI:** 10.64898/2026.12.01.26369388

**Authors:** Dong Cui, Xiang-Yu Ma, Yuan Kong, Yu Bao, Hao Yu

## Abstract

Pheochromocytomas and paragangliomas (PCPGs) are neuroendocrine tumors characterized by constitutive hypoxia signaling, yet the diagnostic value of jointly interrogating hypoxia and oxidative phosphorylation (OXPHOS) programs remains unexplored. We intersected concordantly regulated differentially expressed genes between tumors and normal adrenal medulla from two microarray cohorts (GSE39716, GSE19422) with Hallmark Hypoxia and OXPHOS gene sets, trained a LASSO diagnostic model in GSE39716, and validated it in an external cross-platform cohort (GSE19422), a genotype-resolved cohort (GSE249273), a 735-sample bulk compendium with subtype resolution (which includes the discovery cohorts), and 185,054 single nuclei from 38 samples (36 PCPG tumors and 2 normal adrenal medulla samples). A four-gene signature (STC1, CAV1, PFKP, ALAS1) discriminated PCPG from normal medulla (cross-validated AUC = 0.992; nested cross-validation AUC = 0.980; permutation P = 5.0×10□□; cross-platform external AUC = 0.982, 95% CI 0.952–1.000). STC1, a HIF-target secreted glycoprotein essentially absent from normal adrenal medulla at the transcript level, was specifically induced in pseudohypoxic tumors and confirmed at single-nucleus resolution in SDHB-mutant chromaffin cells (P = 5.0×10⁻³). Consensus molecular subtypes were strongly corroborated by driver genotypes (P = 1.4×10 □¹□), and drug-repurposing analysis nominated MEK inhibitors. This dual-pathway signature is a robust cross-platform diagnostic tool, and STC1 emerges as a pseudohypoxia-specific secreted biomarker with liquid-biopsy potential in PCPG.

## Introduction

Pheochromocytomas and paragangliomas (PCPGs) are rare neuroendocrine tumors arising from chromaffin cells of the adrenal medulla and extra-adrenal paraganglia. Although most PCPGs are cured by surgery, approximately 10–17% develop metastatic disease^1^, and the 2022 WHO classification emphasizes that all PCPGs carry metastatic potential ^2^. Diagnosis currently relies on biochemical testing (plasma free or urinary fractionated metanephrines^3–4^), imaging, and histopathology, but no molecular biomarker is in routine clinical use for diagnosis, subtype stratification, or risk assessment ^5–6^.

PCPGs exhibit the highest degree of heritability among human tumors, with driver mutations in more than 20 susceptibility genes^7–8^. The Cancer Genome Atlas established a molecular taxonomy comprising a pseudohypoxic cluster (Cluster 1; SDHx^9^, VHL^10^, EPAS1^11^, FH^12^ mutations), a kinase-signaling cluster (Cluster 2; RET, NF1, TMEM127^13^, MAX^14^) and a Wnt-altered cluster (Cluster 3; MAML3 fusions, CSDE1) ^15^. A hallmark of PCPG biology — shared even by kinase-cluster tumors — is constitutive pseudohypoxia: stabilization of HIF-1α/2α despite normoxia, driven by accumulation of TCA-cycle oncometabolites (succinate, fumarate, 2-hydroxyglutarate) that inhibit prolyl hydroxylases^9^. Pseudohypoxic signaling is mechanistically coupled to metabolic rewiring, including suppression of mitochondrial oxidative phosphorylation (OXPHOS), producing a Warburg-like phenotype^16^ that is particularly pronounced in SDHB-mutated tumors, the subgroup with the highest metastatic risk ^17–18^.

Despite this well-established biology, the hypoxia and OXPHOS programs have rarely been interrogated jointly for biomarker discovery in PCPG, and existing molecular classifications were derived from driver mutations^19–20^ rather than from reproducible, pathway-level transcriptional signatures. Furthermore, most published PCPG transcriptomic signatures lack independent external validation, limiting their translational credibility. Single-cell and single-nucleus RNA sequencing have recently revealed the cellular architecture of PCPG, including the chromaffin tumor cells, sustentacular cells, and their microenvironment ^21^, offering an opportunity to anchor bulk-tissue signatures to their cellular origins.

Among hypoxia-responsive genes, stanniocalcin-1 (STC1) is a secreted glycoprotein directly transactivated by HIF-1 through a hypoxia-responsive element in its promoter ^22–23^. STC1 is upregulated in several malignancies, where it promotes metastasis and therapy resistance ^24–25^, and circulating STC1 has been proposed as a serum biomarker in lung adenocarcinoma ^26^. To our knowledge, STC1 has never been systematically investigated in PCPG: a PubMed search (November 2026) identified no dedicated study of STC1 in paraganglioma and only incidental mentions in pheochromocytoma expression-profiling studies.

Here, we integrated two microarray cohorts, TCGA-PCPG, a 735-sample harmonized bulk compendium, a genotype-stratified RNA-seq cohort, the Human Protein Atlas^27^, and 38 single-nucleus RNA-seq samples to (i) construct and externally validate a hypoxia–OXPHOS dual-pathway diagnostic signature, (ii) define pathway-based molecular subtypes, validate them against driver genotypes, and map their immune landscapes, (iii) localize the hub genes to their cellular origins at single-nucleus resolution, and (iv) nominate repurposable therapeutics. We identify a four-gene signature (STC1, CAV1, PFKP, ALAS1) and establish STC1 as a pseudohypoxia-specific, tumor-induced secreted biomarker with liquid-biopsy potential.

## Materials and methods

### Data sources

Seven transcriptomic resources were used (Data_resources sheet of the Supplementary Tables workbook); of these, GSE249273, the Human Protein Atlas and the single-nucleus RNA-seq cohort are fully independent of the discovery analysis, whereas GSE19422 contributed to the definition of the candidate gene pool (cross-cohort concordance filtering) but not to model fitting, gene selection, coefficient estimation or thresholding. **GSE39716** (Affymetrix Human Gene 1.0 ST Array, GPL6244; 45 PCPG tumors and 8 normal adrenal medulla samples)^28^ served as the training cohort. **GSE19422** (Agilent-014850 Whole Human Genome 4×44K, GPL6480; 84 tumors and 6 normal adrenal samples)^29^ served as the external cross-platform validation cohort. **TCGA-PCPG** (179 primary tumors; HiSeqV2 normalized RNA-seq, UCSC Xena^30^) was used for molecular subtyping and immune deconvolution. Subtype-resolved differential expression was obtained from Supplementary Data 5 of Zethoven et al.^21^ (a harmonized bulk-tissue compendium of 735 microarray and RNA-seq samples, which includes the two discovery cohorts; we used Supplementary Data 5 as corrected in the 2023 Author Correction^31^). **GSE249273** (53 paragangliomas profiled by bulk RNA-seq, STAR gene-level counts)^32^ provided genotype-stratified validation (pseudohypoxic drivers EPAS1/VHL/SDHx/SLC25A11^33^, n = 34, vs kinase-signaling drivers RET/NF1/MAX, n = 7). Single-nucleus RNA-seq data from **38 samples** (36 PCPG tumors and 2 normal adrenal medulla samples; Zethoven et al.^21^; Flynn et al.^17^; accessed via the figshare data package PPGL snRNA (Zethoven/Flynn) HG38, DOI: 10.6084/m9.figshare.30597341, CC BY 4.0) were used for cellular localization. Normal adrenal gland baselines (bulk RNA nTPM, single-cell RNA nCPM, immunohistochemistry) were obtained from the Human Protein Atlas (HPA). The MSigDB^34–35^ Hallmark Hypoxia (n = 200) and Hallmark Oxidative Phosphorylation (n = 200) gene sets defined the two pathways.

### Differential expression analysis

For GSE39716, probe sets were mapped to gene symbols using the GPL6244 platform annotation (mygene); for GSE19422, probes were mapped using the GPL6480 SOFT annotation. When multiple probes targeted the same gene, the mean expression was used. Differential expression between tumors and normal samples was assessed with the two-sided Welch t-test on log2-transformed intensities, and P values were adjusted by the Benjamini–Hochberg procedure. Genes with FDR < 0.05 and |log2 fold change| > 0.5 were considered differentially expressed. Because the two cohorts used different normal-tissue comparators (microdissected adrenal medulla in GSE39716 vs whole adrenal gland in GSE19422), genes significant in both cohorts were required to show a concordant direction of change; 131 genes with discordant directions were excluded. The remaining 220 concordantly up- and 262 concordantly downregulated genes were intersected with the two Hallmark gene sets, yielding 21 dual-pathway candidate genes.

### Functional enrichment

Over-representation analysis of concordantly up- and downregulated genes was performed with Enrichr^36–37^ against MSigDB_Hallmark_2020 and KEGG_2021_Human; terms with adjusted P < 0.05 were considered significant.

### Diagnostic signature construction

Expression values of the 21 candidate genes were z-score standardized independently within each cohort to accommodate cross-platform differences. In the training cohort, LASSO logistic regression (glmnet, family = binomial, alpha = 1) with 10-fold cross-validation selected the penalty at lambda.min (stabilized over 100 repetitions), retaining four genes with non-zero coefficients. Because complete separation occurred between tumor and normal samples, the four genes were refit as a ridge-penalized logistic model (rms::lrm with penalty optimized by pentrace, effective penalty 0.1), and the penalized coefficients defined the diagnostic risk score. Internal validity was assessed three ways: repeated 10-fold cross-validation of the full selection procedure; nested cross-validation (outer stratified 5-fold, 20 repeats; inner 10-fold for penalty selection) providing an unbiased performance estimate; and a permutation test (2,000 random label permutations of the complete selection-and-fitting pipeline). A sensitivity analysis retaining the two discordant genes (SDC2, LDHA) quantified the impact of the concordance filter.

### Model evaluation

Discrimination was quantified by the area under the receiver operating characteristic curve (AUC) with 95% confidence intervals; AUCs of competing candidate pools were compared with the paired DeLong test^38^ (pROC^39^). The classification threshold was determined by the Youden index^40^ in the training cohort and frozen before external application; sensitivity and specificity are reported with exact (Clopper–Pearson) 95% confidence intervals. Calibration was assessed with calibration curves (1,000 bootstrap repetitions) and mean absolute error (MAE). Clinical utility was evaluated by decision curve analysis (dcurves^41^). A nomogram was constructed for individualized probability estimation. External validation applied the frozen coefficients and within-cohort z-score transformation to GSE19422 without retraining. For hypoxia-stratified analyses, tumors were dichotomized at the median Hallmark Hypoxia ssGSEA score.

### Immune deconvolution and subtype immune landscape

Single-sample gene set enrichment analysis (ssGSEA^42^; gseapy^43^, min_size = 5, max_size = 2000) was performed on TCGA-PCPG expression data using the Bindea^44^ 23-immune-cell panel together with the Hallmark Hypoxia and OXPHOS gene sets. Immune scores were compared between molecular subtypes with the Wilcoxon rank-sum test (FDR-adjusted), and Spearman correlations were computed between hub gene expression and immune cell scores.

### Consensus molecular subtyping

Consensus clustering was performed on the 20 candidate genes quantified in TCGA (of 21; AK4 was not assayed) in 179 TCGA-PCPG tumors following the ConsensusClusterPlus algorithm^45^: 500 resampling iterations, each drawing 80% of tumors, with agglomerative hierarchical clustering (average linkage) on 1 − Spearman correlation distance. The optimal cluster number was selected from the consensus CDF area and the delta-area criterion (k = 2). Cluster labels were assigned by the Hallmark Hypoxia ssGSEA score (higher = pseudohypoxic-like), independently of any single gene. Cluster identity was independently validated against driver genotype (pseudohypoxic drivers: SDHx/VHL/EPAS1/FH/MDH2/EGLN1; vs non-pseudohypoxic drivers, comprising kinase-signaling RET/NF1/MAX/TMEM127/HRAS/BRAF and Wnt-altered MAML3/CSDE1) with the Fisher exact test. Agreement with the partition derived from alternative gene sets was quantified by the adjusted Rand index (ARI). Associations between subtypes and the GDC ‘malignant’ diagnosis annotation (a proxy for metastatic disease) were explored with the Fisher exact test after excluding non-PCPG and unreported diagnoses (n = 15).

### Single-nucleus RNA-seq analysis

Single-nucleus RNA-seq data from 38 samples (36 PCPG tumors and 2 normal adrenal medulla samples from the Zethoven et al. and Flynn et al. cohorts; Cell Ranger filtered matrices, uniformly reprocessed by the data providers with Cell Ranger 9.0.1^46^ against the GRCh38 reference; per-sample genotypes and hub-gene expression in Supplementary Table S10) were processed with Seurat v6^47^ (R 4.5.2). Nuclei with 300–6,000 detected genes and <10% mitochondrial reads were retained (185,054 of 188,778 nuclei). Data were log-normalized; 2,000 variable features entered PCA (30 components); graph-based clustering used the first 20 PCs at resolution 0.4, followed by UMAP embedding. Clusters were annotated with canonical markers — chromaffin (CHGA, CHGB, PNMT, TH, DBH), Schwann cell–like (sustentacular) cells (SCLC; SOX10, S100B, PLP1), endothelial (PECAM1, VWF, CLDN5), fibroblast (COL1A1, DCN, COL3A1), macrophage (CD163, CD68, LYZ), T/NK (CD3D, NKG7, CD8A), smooth muscle (ACTA2, MYH11, TAGLN) — based on cluster-level average expression, and hub-gene expression was summarized as cluster-average expression per cell type. Genotype association of chromaffin-cell hub-gene expression was tested per sample (SDHB-mutated tumors, n = 11, of which 9 derived from the Flynn cohort, vs all other samples, n = 27, including the two normal adrenal medulla samples) with the Wilcoxon rank-sum test. Sample annotations follow Zethoven et al. Supplementary Data 1; where the main text of that publication conflicts with its Supplementary Data 1 (samples E210, E211 and E235), Supplementary Data 1 was used, as flagged in Supplementary Table S10. No cross-study batch correction was applied: genotype associations were tested at the sample level, and cell-type annotation relied on canonical markers that were consistently expressed across both cohorts.

### Drug repurposing analysis

Known drug–gene interactions for the four hub genes were retrieved from DGIdb^48^ v5 (GraphQL API). Signature-reversal analysis was performed with Enrichr^36–37^ against the LINCS^49^ L1000 Chem_Pert_up and Chem_Pert_down libraries, querying the concordantly up- and downregulated gene lists respectively; compounds were ranked by aggregate frequency in the top-100 reversal hits across cell lines and doses.

### Human Protein Atlas validation

Normal adrenal gland expression of the hub genes was obtained from the Human Protein Atlas (v26; www.proteinatlas.org)^27^: bulk tissue RNA (nTPM), single-cell-type RNA (nCPM in medullary and cortical cells), and immunohistochemistry (antibodies HPA023918 and CAB018625 for STC1). Of note, HPA adrenal immunohistochemistry covers cortical glandular cells; medulla-specific immunohistochemistry is not available in this resource.

### Statistical analysis

Analyses were performed in R 4.5.2 (Seurat 6.0, glmnet, rms, pROC, dcurves) and Python 3.12 (pandas, numpy, scipy, scikit-learn, gseapy). Unless otherwise stated, tests were two-sided with P < 0.05 considered significant; multiple testing was controlled by the Benjamini–Hochberg method.

## Results

### Hypoxia–OXPHOS dual-pathway candidate genes in PCPG

Differential expression analysis between PCPG tumors and normal adrenal tissue comparators (microdissected adrenal medulla in GSE39716; whole adrenal gland in GSE19422) identified 1,780 DEGs in the training cohort (GSE39716, 45 tumors vs 8 normal medulla samples; 755 up- and 1,025 downregulated) and 3,052 DEGs in the validation cohort (GSE19422, 84 tumors vs 6 normal adrenal samples; 1,837 up- and 1,215 downregulated), with 613 genes shared between the two cohorts (Supplementary Table S1; counts therein are given on the 15,548 genes common to both platforms). Of the shared DEGs, 220 were concordantly upregulated and 262 concordantly downregulated in both cohorts (Supplementary Table S2), whereas 131 genes showed significant but opposite directions and were excluded from candidate selection. Intersection of the concordant genes with the MSigDB Hallmark Hypoxia (n = 200) and Oxidative Phosphorylation (n = 200) gene sets yielded 21 dual-pathway candidate genes (Figure 1D, Supplementary Table S3). Two additional dual-pathway genes, SDC2 and LDHA, were significant in both cohorts but with opposite directions (SDC2 logFC −0.89 in GSE39716 vs +2.07 in GSE19422), plausibly reflecting the different normal comparators: SDC2 is strongly medulla-enriched at baseline (130.7 vs 2.7 nCPM in medullary vs cortical cells, HPA), so a tumor can appear downregulated against medulla yet upregulated against whole adrenal. These two genes were excluded from the candidate set and analyzed separately. In contrast, ALAS1, later selected into the diagnostic signature, was concordantly downregulated against both normal comparators (logFC −2.30 vs microdissected medulla in GSE39716; −2.15 vs whole adrenal in GSE19422), indicating that its downregulation is robust to the choice of normal reference. Functional enrichment of the concordant DEGs showed that upregulated genes were enriched for angiogenesis and epithelial–mesenchymal transition, whereas downregulated genes were enriched for cortisol biosynthesis and steroidogenesis (Figure 1E), reflecting the adrenocortical component of the whole-adrenal normal comparator used in GSE19422 (GSE39716 used microdissected medulla) rather than a tumor-intrinsic program.

**Figure 1.**
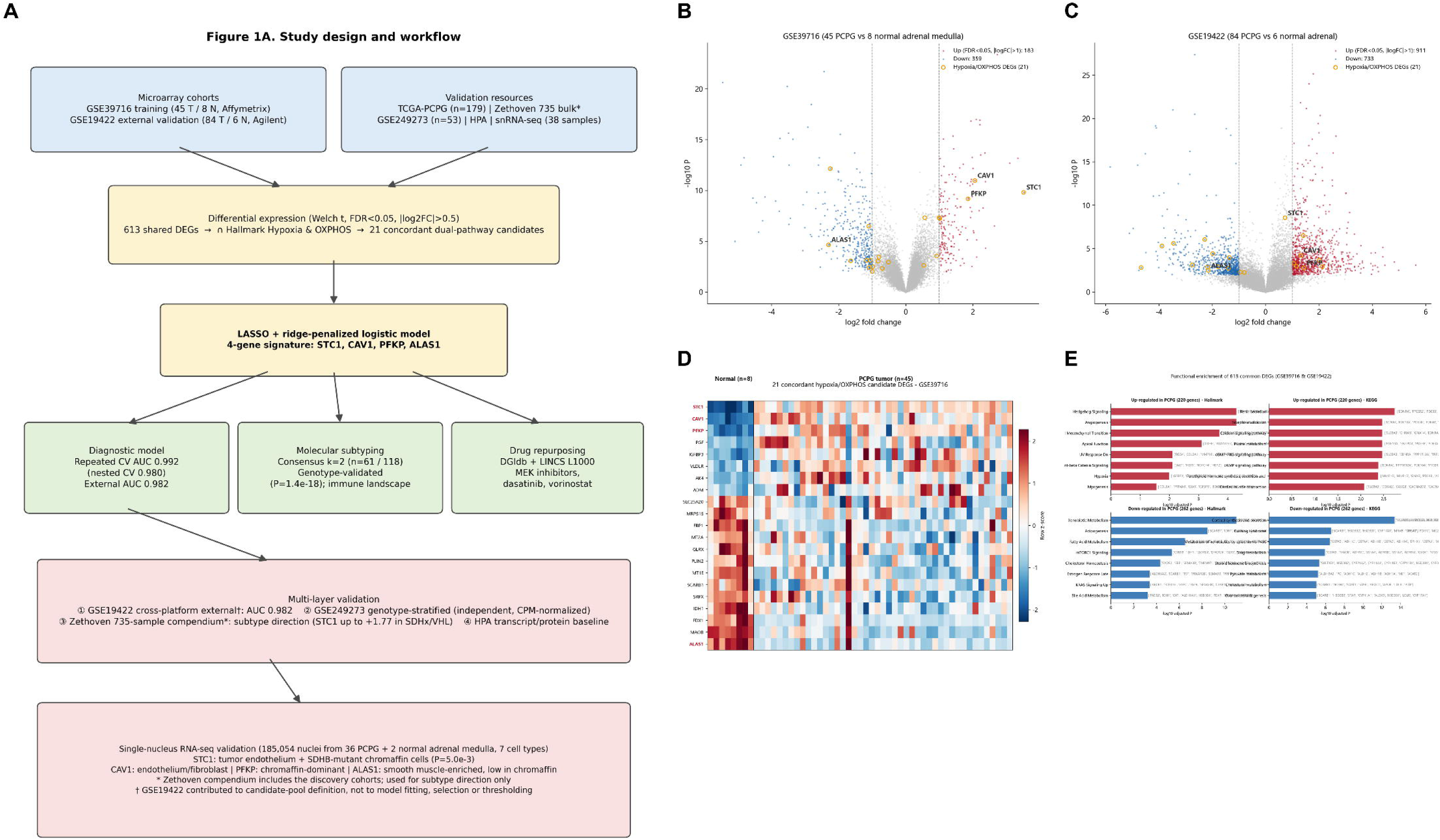
Study design and dual-pathway candidate identification. (A) Overall workflow. (B, C) Volcano plots of differentially expressed genes (DEGs) between PCPG tumors and normal adrenal medulla in GSE39716 (B) and GSE19422 (C) (Welch t-test; FDR < 0.05 and |log2 fold change| > 0.5); orange circles mark the 21 concordant hypoxia/OXPHOS candidates. (D) Expression heatmap of the 21 dual-pathway candidate genes in GSE39716. (E) Enrichr over-representation analysis of concordantly upregulated (upper) and downregulated (lower) DEGs.

### A four-gene hypoxia–OXPHOS diagnostic signature with cross-platform external validation

LASSO logistic regression on the 21 concordant candidates selected four hub genes in GSE39716 (Figure 2A, B): STC1 (ridge-penalized coefficient +2.57, OR per SD 13.0), CAV1 (+2.27, OR 9.7) and PFKP (+1.14, OR 3.1) as tumor-upregulated markers, and ALAS1 (−0.17, OR 0.84) as a tumor-downregulated marker (Supplementary Table S4). Because of complete separation between tumor and normal samples, ridge penalization (penalty = 0.1) was applied; per-coefficient Wald P values were non-significant (Supplementary Table S4), as expected under shrinkage with separation; inference therefore relies on resampling. The four-gene score achieved an apparent AUC of 1.000, a repeated 10-fold cross-validated AUC of 0.992 (95% interval 0.986–1.000), and a nested cross-validation AUC of 0.980 ± 0.002 in the training cohort; 2,000 label permutations of the full pipeline gave a 95th percentile of 0.722 (permutation P = 5.0×10□□; repeated cross-validation folds, nested cross-validation and permutation results in Supplementary Table S9). In the external cross-platform validation cohort GSE19422 (Agilent two-color platform), the frozen model achieved an AUC of 0.982 (95% CI 0.952–1.000; Figure 2C); at the training-frozen Youden threshold, sensitivity was 0.917 (77/84; 95% CI 0.836–0.966) and specificity 1.000 (6/6; 95% CI 0.541–1.000). Calibration was excellent (mean absolute error 0.011; Figure 2E), and decision curve analysis demonstrated clinical net benefit across a wide range of threshold probabilities in both cohorts (Figure 2F). A nomogram integrating the four genes was constructed for individualized risk estimation (Figure 2D). A sensitivity analysis deliberately retaining the two direction-discordant genes (SDC2, LDHA) in the candidate set produced a SDC2-containing model whose external AUC fell to 0.827, demonstrating that the concordance filter is critical for cross-platform transportability. Notably, the direction-discordant 23-gene pipeline achieved a marginally higher internal nested cross-validation AUC than the filtered pipeline (0.983 vs 0.980), because SDC2 is discriminative within GSE39716: internal resampling alone cannot reveal cross-platform non-transportability (Supplementary Table S9).

**Figure 2.**
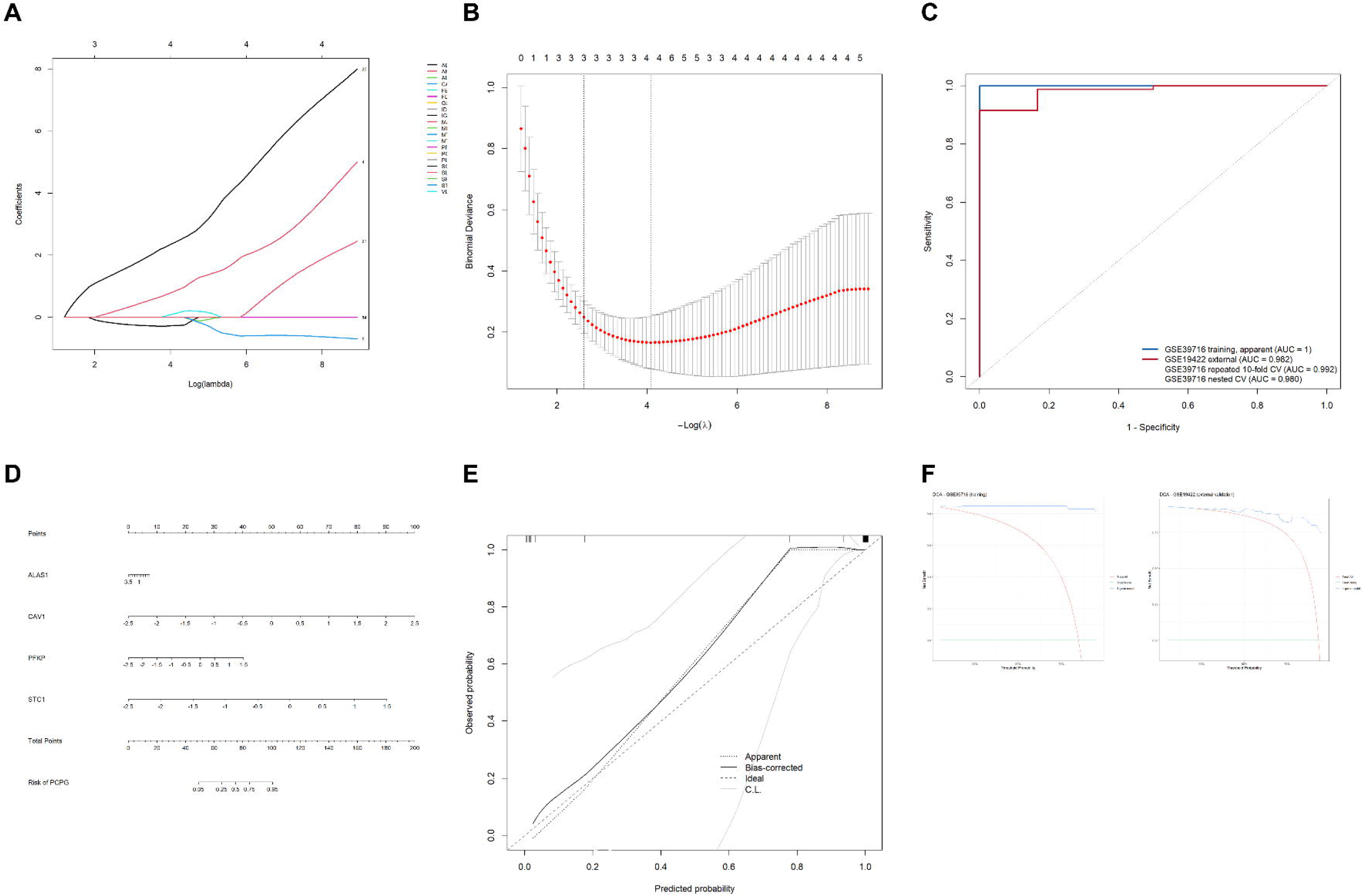
Construction and external validation of the four-gene diagnostic signature. (A) LASSO coefficient paths. (B) Ten-fold cross-validation curve; the dotted line indicates lambda.min. (C) Receiver operating characteristic curves in the training cohort (GSE39716, apparent AUC = 1.000; repeated 10-fold cross-validated AUC = 0.992; nested-CV AUC = 0.980) and the external cross-platform validation cohort (GSE19422, frozen-model AUC = 0.982, 95% CI 0.952–1.000). (D) Nomogram integrating the four hub genes. (E) Calibration curve (mean absolute error = 0.011). (F) Decision curve analysis in the training (left) and external validation (right) cohorts.

A more parsimonious three-gene model excluding PFKP (STC1, CAV1, ALAS1) achieved a marginally higher external AUC (0.988 vs 0.982; Supplementary Table S9). We nevertheless retained PFKP: it is the signature’s marker of glycolytic rewiring within the dual-pathway concept and showed the strongest pseudohypoxia-subtype association of the four genes in the harmonized compendium (C1B1 logFC +1.80, adj. P = 4.2×10□□□); moreover, a difference of 0.006 AUC units estimated against only six normal samples is well within sampling variability, so biological completeness of the hypoxia–OXPHOS signature was prioritized over a negligible numerical gain. To test whether the dual-pathway design itself contributes to performance, the identical pipeline was applied to the two single-pathway candidate pools (15 Hypoxia-only and 6 OXPHOS-only concordant genes): both performed well in the external cohort (AUC 0.986 and 0.954, respectively) but neither exceeded the dual-pathway pool evaluated on the same LASSO-coefficient basis (0.998; paired DeLong P = 0.30 and P = 0.076; Supplementary Table S9). With only six normal controls these differences are not statistically resolvable, so the dual-pathway design is advocated on grounds of biological completeness and subtype interpretability rather than a proven accuracy advantage.

### Multi-cohort and protein-level validation of the hub genes

The directionality and subtype specificity of the four hub genes were examined in three complementary resources, of which GSE249273 and the Human Protein Atlas are fully independent of the discovery cohorts (as is the single-nucleus cohort analyzed below). First, in the Zethoven harmonized bulk-tissue compendium (735 samples; Supplementary Data 5 as corrected in the 2023 Author Correction^31^; this compendium includes the discovery cohorts and therefore corroborates subtype directionality rather than providing independent validation), all four genes behaved concordantly with the model: STC1 was specifically upregulated in the pseudohypoxic subtypes C1A1 (SDHx, logFC +1.03, adj. P = 2.1×10⁻¹³) and C1B1 (VHL, +1.77, adj. P = 1.4×10□³□) and downregulated in kinase-signaling and cortical-admixture subtypes. PFKP showed the same pseudohypoxia-associated pattern (C1B1 +1.80, adj. P = 4.2×10 □□□; C1A1 +0.71, adj. P = 9.1×10⁻¹¹; down to −1.26 in C2B2/MAML3), as did CAV1 (up to +1.71 in C1A2) (Figure 3A). Second, in GSE249273, a cohort of 53 paragangliomas enriched for EPAS1-mutated tumors arising in chronically hypoxemic patients, library-size–normalized expression (CPM) was compared between pseudohypoxic-driver tumors (EPAS1/VHL/SDHx/SLC25A11, n = 34) and kinase-driven tumors (RET/NF1/MAX, n = 7); the remaining 12 of the 53 tumors (11 without an identified driver, one MAML3 fusion) were not included in this genotype-class comparison (Figure 3B). STC1 and CAV1 were significantly higher in the pseudohypoxic group (STC1 median 207 vs 36 CPM, P = 8×10□□; CAV1 median 75 vs 9 CPM, P = 8×10 □□), whereas ALAS1 was lower (median 31 vs 46 CPM, P = 4.6×10⁻³), consistent with OXPHOS suppression; PFKP trended higher without reaching significance (P = 0.238).

**Figure 3.**
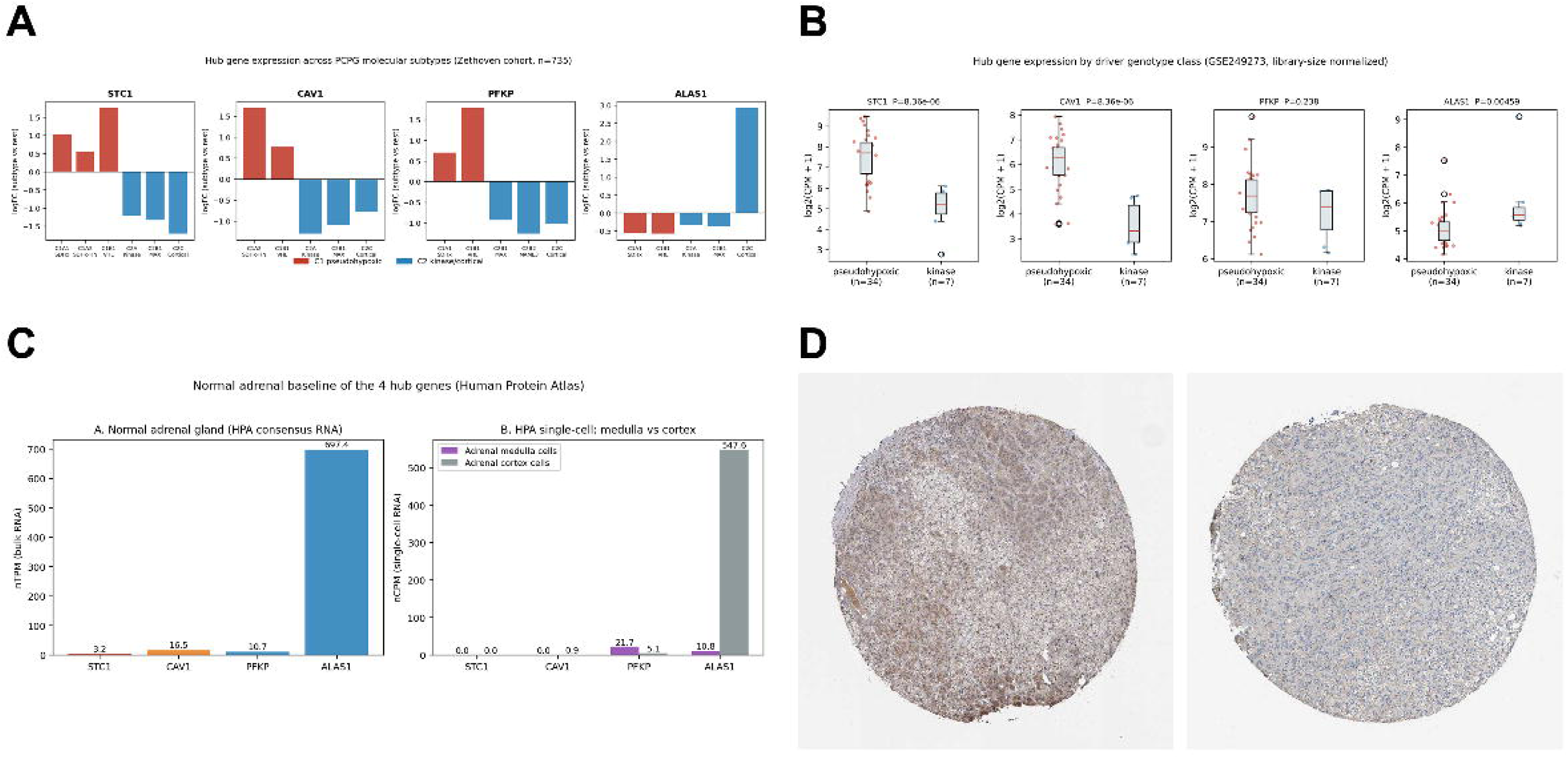
Multi-layer external validation of the hub genes. (A) Subtype-resolved log fold changes of the four hub genes in the Zethoven harmonized bulk-tissue compendium (735 samples, microarray and RNA-seq; 2023-corrected Supplementary Data 5; C1A1/C1A2, SDHx; C1B1, VHL; C2A/C2B1, kinase-signaling; C2B2, MAML3-fusion; C2C, cortical admixture; the compendium includes the discovery cohorts). (B) Library-size–normalized (CPM) hub gene expression by driver genotype class in GSE249273 (pseudohypoxic, n = 34, vs kinase-signaling, n = 7; Mann–Whitney test; the identical P values for STC1 and CAV1 are not an error: both genes yield the same rank statistic, U = 229, in this cohort). (C) Normal adrenal gland baseline from the Human Protein Atlas: bulk RNA (nTPM, left) and medullary vs cortical single-cell RNA (nCPM, right). (D) STC1 immunohistochemistry in normal adrenal gland with two independent antibodies (HPA023918, low, left; CAB018625, not detected, right); note that HPA adrenal IHC samples cortical glandular cells. Images: Human Protein Atlas (version 26), used under CC BY 4.0^27^, available from www.proteinatlas.org/ENSG00000159167-STC1/tissue/adrenal+gland.

Third, at the protein and cellular baseline level, the Human Protein Atlas showed that STC1 is essentially absent from normal adrenal medulla (0.0 nCPM in medullary cells by single-cell RNA-seq; adrenal IHC staining low/not detected with two independent antibodies, HPA023918 and CAB018625 — noting that HPA adrenal IHC covers cortical glandular cells, so medulla-specific protein confirmation remains pending). ALAS1 is highly expressed in the normal gland (697 nTPM bulk, the highest of all human tissues, driven by cortical rather than medullary cells: 547.6 vs 10.8 nCPM) and PFKP shows moderate medullary baseline expression (21.7 vs 5.1 nCPM in medullary vs cortical cells) (Figure 3C, D; Supplementary Table S8). Together, these data support a model in which STC1 is induced de novo by pseudohypoxic signaling in PCPG, PFKP marks the glycolytic rewiring of the same program, and ALAS1 — a mitochondrial heme-biosynthetic enzyme expressed predominantly in adrenal cortex rather than medulla — is suppressed in parallel with the OXPHOS program.

Finally, when benchmarked against six established HIF-target hypoxia markers (CA9, VEGFA, SLC2A1, PGK1, NDRG1, ADM), STC1 was the only marker achieving AUC ≥ 0.84 in every tested layer — tumor vs normal in both microarray cohorts, pseudohypoxic vs kinase subtypes in TCGA, and pseudohypoxic vs kinase genotypes in GSE249273 (mean AUC 0.918 vs 0.584–0.819 for the classic markers; several classics failed to transport across platforms, e.g. CA9 AUC 0.326 in GSE19422; Supplementary Table S11).

### Consensus clustering defines two genotype-validated hypoxia/OXPHOS molecular subtypes

Consensus clustering of 179 TCGA-PCPG tumors based on the 20 quantified candidate genes (500 resampling iterations) identified an optimal partition at k = 2 (Figure 4A, B): C1 (pseudohypoxic-like, n = 61) and C2 (kinase-like, n = 118). The partition was robust: it showed 84.9% label concordance (adjusted Rand index 0.49) with the partition derived from the full 22-gene dual-pathway set (per-sample assignments and driver-genotype annotation in Supplementary Table S6), and subtype identity was strongly corroborated by an independent driver-genotype annotation layer — 86.8% (33/38) of genotyped C1 tumors carried pseudohypoxic drivers (SDHx/VHL/EPAS1) versus 5.5% (4/73) of C2 tumors (Fisher exact P = 1.4×10□¹□; Figure 4E). The two subtypes were biologically coherent: C1 showed significantly higher Hallmark Hypoxia ssGSEA scores (FDR = 2.9×10 □□) and lower OXPHOS scores (FDR = 4.3×10⁻³), and all four hub genes differed between subtypes in the expected directions (STC1 P = 1.0×10⁻¹³; Figure 4C). Exploratory analysis of the GDC ‘malignant’ diagnosis annotation (available for 164 tumors) showed a numerically higher rate in C1 that did not reach significance (30.2% [16/53] vs 22.5% [25/111], Fisher P = 0.34); likewise, driver genotype itself was not associated with this annotation in TCGA (SDHB 28.6% [4/14] vs other drivers 24.1% [21/87]), and the four-gene diagnostic score did not discriminate it (AUC = 0.52). The GDC ‘malignant’ label is therefore an unreliable metastasis proxy in this cohort, consistent with the primary-surgery ascertainment of TCGA-PCPG, and metastatic propensity was not claimed further.

**Figure 4.**
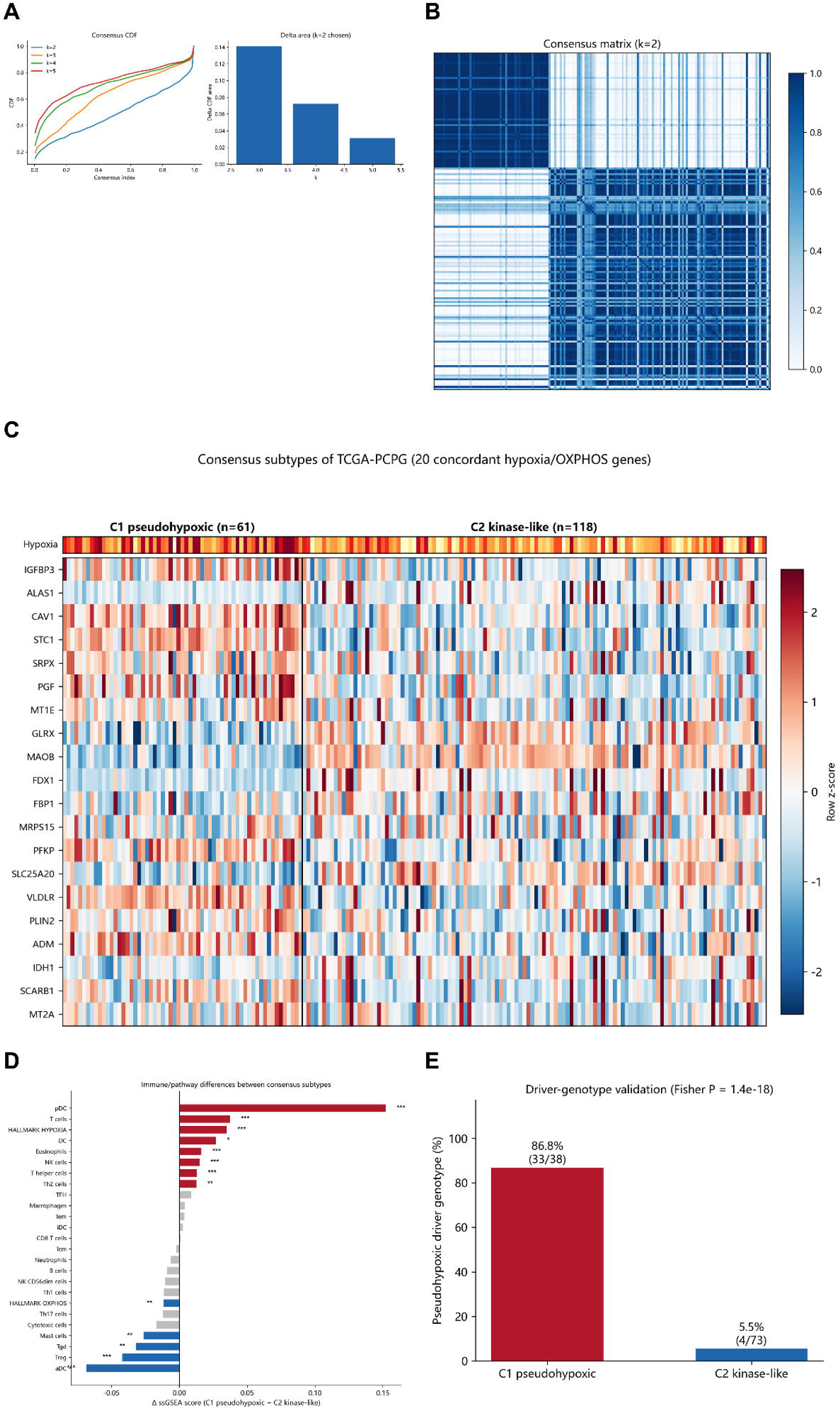
Consensus molecular subtypes of TCGA-PCPG. (A) Consensus cumulative distribution function (CDF) and delta-area plot; k = 2 was optimal. (B) Consensus matrix at k = 2. (C) Expression heatmap of the 20 quantified candidate genes across the C1 pseudohypoxic-like (n = 61) and C2 kinase-like (n = 118) subtypes. (D) Differences in ssGSEA immune and pathway scores between subtypes (Wilcoxon, FDR-adjusted). (E) Independent driver-genotype validation of subtype identity (pseudohypoxic drivers 86.8% [33/38] in C1 vs 5.5% [4/73] in C2; Fisher exact P = 1.4×10□¹ □).

### Immune landscape of the hypoxia/OXPHOS subtypes

ssGSEA deconvolution with the Bindea 23-cell-type panel revealed that the C1 pseudohypoxic subtype harbored a distinct immune microenvironment characterized by enrichment of plasmacytoid dendritic cells (FDR = 3.0×10⁻¹¹), T cells, T helper cells, NK cells and eosinophils, together with reduced activated dendritic cells (FDR = 2.5×10□□), regulatory T cells (FDR = 2.1×10 □□) and mast cells (Figure 4D, Figure 5A). Hypoxia-stratified analysis (median Hallmark Hypoxia score split) gave concordant patterns (Figure 5B). Correlations between hub gene expression and immune infiltration were modest in magnitude (all |r| ≤ 0.24; strongest: STC1–pDC, r = 0.24; PFKP maximum |r| = 0.15; Figure 5C, Supplementary Table S5), suggesting that the immune remodeling tracks with the subtype state rather than being directly driven by individual hub genes.

**Figure 5.**
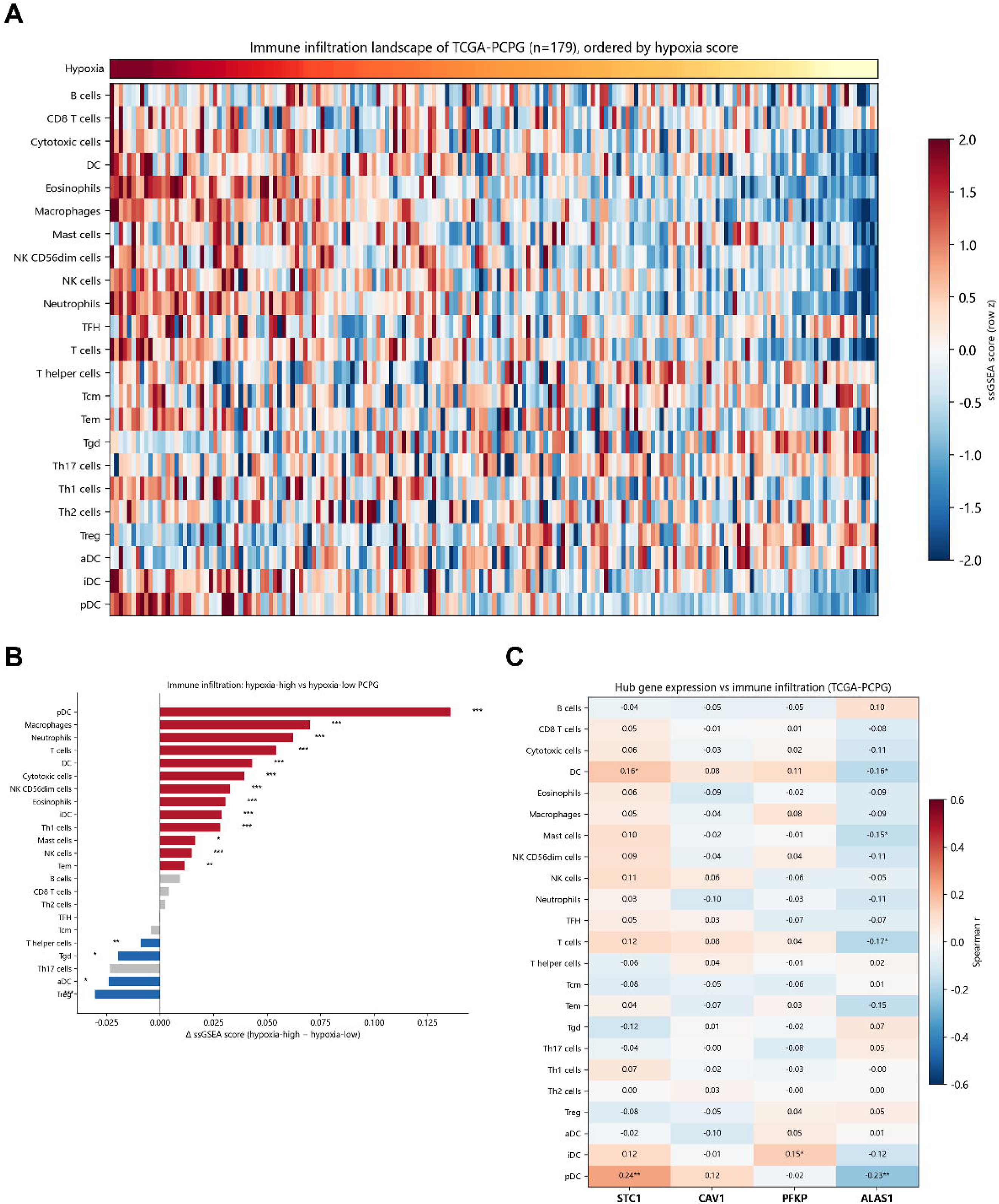
Immune landscape of the hypoxia/OXPHOS subtypes. (A) ssGSEA scores of 23 immune cell types (Bindea panel) across 179 TCGA-PCPG tumors, ordered by Hallmark Hypoxia score. (B) Immune cell differences between hypoxia-high and hypoxia-low tumors (median Hallmark Hypoxia ssGSEA score split). (C) Spearman correlations between hub gene expression and immune cell scores.

### Single-nucleus RNA-seq resolves the cellular origin of the hub genes and confirms pseudohypoxia-driven STC1 induction

To resolve the cellular origin of the four hub genes at single-cell resolution, we analyzed single-nucleus RNA-seq data from 38 samples (27 PCPG tumors and 2 normal adrenal medulla samples from the Zethoven cohort and 9 SDHB-mutated tumors from Flynn et al.; Supplementary Table S10), yielding 185,054 high-quality nuclei. Marker-based annotation of 41 clusters identified seven major populations (Figure 6A, B): chromaffin tumor cells (156,573 nuclei, 84.6%; CHGA/CHGB/TH/DBH), macrophages (10,098; CD163/CD68/LYZ), endothelial cells (7,035; PECAM1/VWF/CLDN5), fibroblasts (4,637; COL1A1/DCN/COL3A1), T/NK cells (3,381; CD3D/NKG7/CD8A), Schwann cell–like sustentacular cells (SCLC; 2,843; SOX10/S100B/PLP1) and smooth muscle cells (487; ACTA2/MYH11/TAGLN).

**Figure 6.**
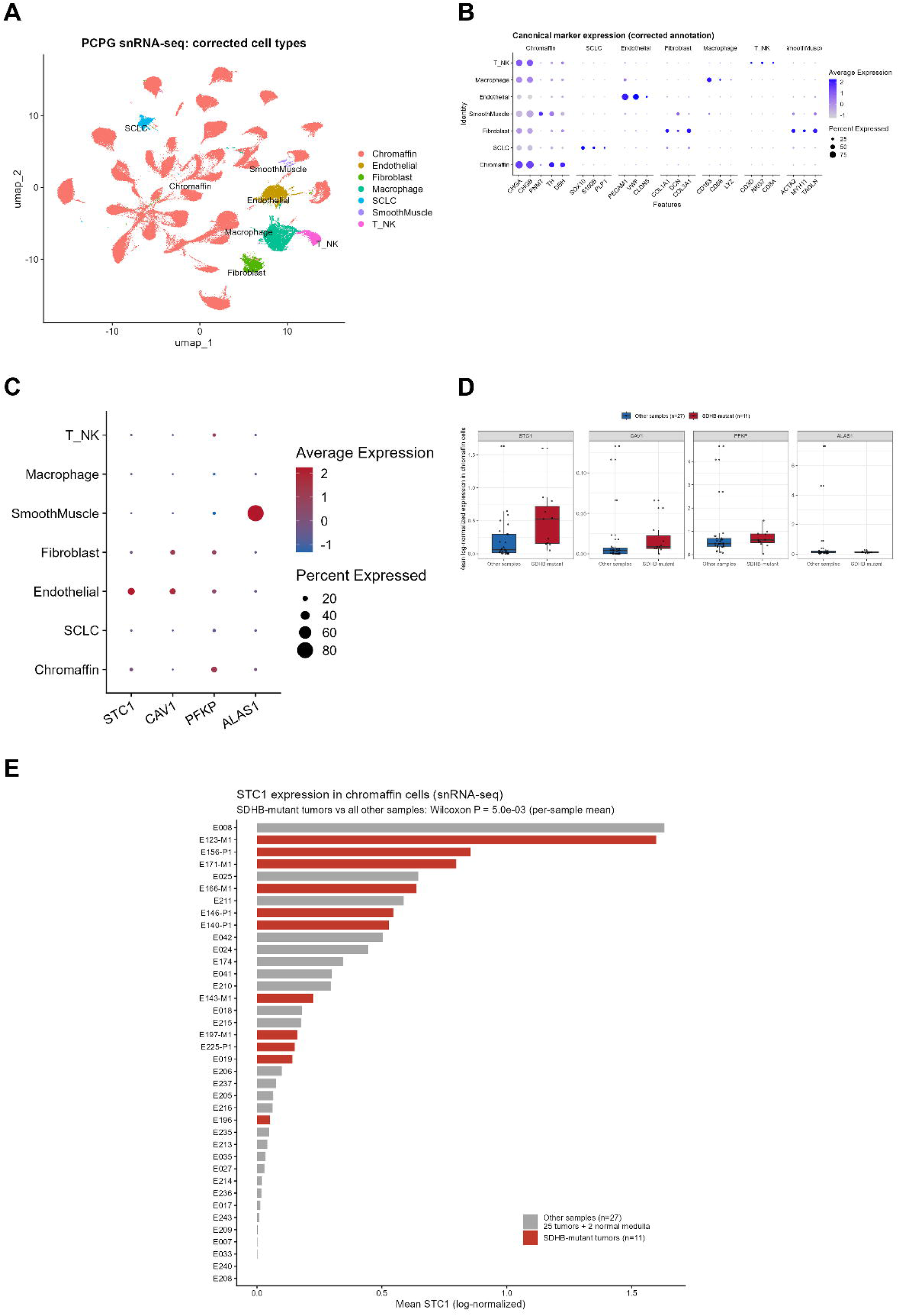
Single-nucleus RNA-seq validation (38 samples: 36 PCPG tumors and 2 normal adrenal medulla; 185,054 nuclei). (A) UMAP embedding colored by marker-based cell-type annotation (SCLC, Schwann cell–like sustentacular cells). (B) Canonical marker expression by cell type. (C) Hub gene expression by cell type (dot size, fraction expressing; color, mean expression). (D) Per-sample hub gene expression in chromaffin cells, SDHB-mutated tumors vs all other samples (Wilcoxon). (E) Per-sample mean STC1 expression in chromaffin cells; SDHB-mutated tumors are shown in red (Wilcoxon P = 5.0×10⁻³; the comparison group, n = 27, comprises 25 tumors of other genotypes and 2 normal adrenal medulla samples).

Hub-gene expression was compartment-resolved (Figure 6C, D; Supplementary Table S10b). CAV1 was essentially confined to endothelial cells and fibroblasts (cluster-average 1.34 and 0.93 vs 0.02 in chromaffin cells). PFKP, consistent with its housekeeping glycolytic role, was broadly expressed but highest in chromaffin tumor cells (0.69). ALAS1 was low across the major tumor compartments (chromaffin 0.41), with the exception of the small smooth-muscle cluster (487 nuclei; cluster average 6.81), in line with suppression of the heme-biosynthetic program, which is cortical-predominant in the normal gland (HPA bulk 697.4 nTPM; cortical 547.6 vs medullary 10.8 nCPM). STC1 displayed a dual pattern: the highest average expression was found in tumor endothelial cells (3.14), compatible with the HIF-driven neoangiogenic program of pseudohypoxic PCPG, together with prominent expression in a discrete subset of chromaffin tumor cells. Beyond individual genes, per-nucleus Hallmark Hypoxia and OXPHOS module scores defined a metabolic continuum whose state composition tracked driver genotype (Supplementary Figure S1): chromaffin nuclei of VHL-mutated tumors were 84–91% hypoxic-state, the RET-mutated tumor retained 76% OXPHOS-state nuclei, and a subset of SDHB-mutated tumors — including the E123-M1 metastasis (69%) and the E156-P1 primary tumor (64%) — was dominated by a dual-high state, whereas the two normal medulla samples were predominantly intermediate-state — a cellular mirror of the bulk C1/C2 axis.

Importantly, chromaffin-cell STC1 expression was genotype-dependent (Figure 6E; Supplementary Table S10). Per-sample mean STC1 in chromaffin nuclei was significantly higher in SDHB-mutated tumors than in all other samples (median 0.53 vs 0.06, Wilcoxon P = 5.0×10⁻³, n = 11 vs 27, the latter comprising 25 tumors of other genotypes and the two normal medulla samples), and CAV1 showed a weaker concordant association (P = 0.025), whereas PFKP and ALAS1 did not differ significantly by genotype (P = 0.31 and 0.63). Together with the near-absence of STC1 from normal adrenal medulla at the transcript level (0.0 nCPM in medullary cells in HPA single-cell data; chromaffin STC1 means of 0.0007 and 0.008 in the two normal medulla samples analyzed here, vs 0.53 in SDHB-mutated tumors; protein-level medullary confirmation pending), these data establish STC1 as a pseudohypoxia-induced secreted marker produced by both tumor cells and tumor endothelium, and provide a cellular mechanistic basis for its biomarker potential.

### Drug repurposing analysis nominates MEK inhibition as a candidate strategy

DGIdb interrogation of the four hub genes returned nine curated drug–gene interactions (Supplementary Table S7a). ALAS1 returned five curated interactions (an isoniazid–pyrazinamide–rifampin combination, ethambutol hydrochloride, clofarabine, MC-1 and etoposide), none of obvious immediate relevance to PCPG. The CAV1 interactions (eperisone, tolperisone, testosterone, dehydrated alcohol) are of low clinical relevance and are listed for completeness. No small-molecule ligand is known for the secreted glycoprotein STC1 or for PFKP (Figure 7B), supporting antibody-based rather than small-molecule strategies for STC1. Complementary signature-reversal analysis using LINCS L1000 identified compounds whose perturbation signatures oppose the PCPG dual-pathway signature (Supplementary Table S7b): MEK inhibitors were among the top-ranked candidates, with PD-0325901 clearly leading (18 top-100 hits across cell lines and doses; best P = 2.6×10 □¹□) and PD-184352 (best P = 2.9×10□¹ □), trametinib (best P = 3.8×10⁻¹²) and AZD-8330 all among the top-ranked compounds, together with the SRC inhibitor dasatinib (P = 2.3×10□□) and the approved HDAC inhibitor vorinostat (Figure 7A). These findings are concordant with preclinical evidence implicating MAPK/mTOR signaling in SDHB-deficient PCPG and nominate MEK inhibition as a testable but still hypothesis-level repurposing strategy, particularly for pseudohypoxic-subtype tumors.

**Figure 7.**
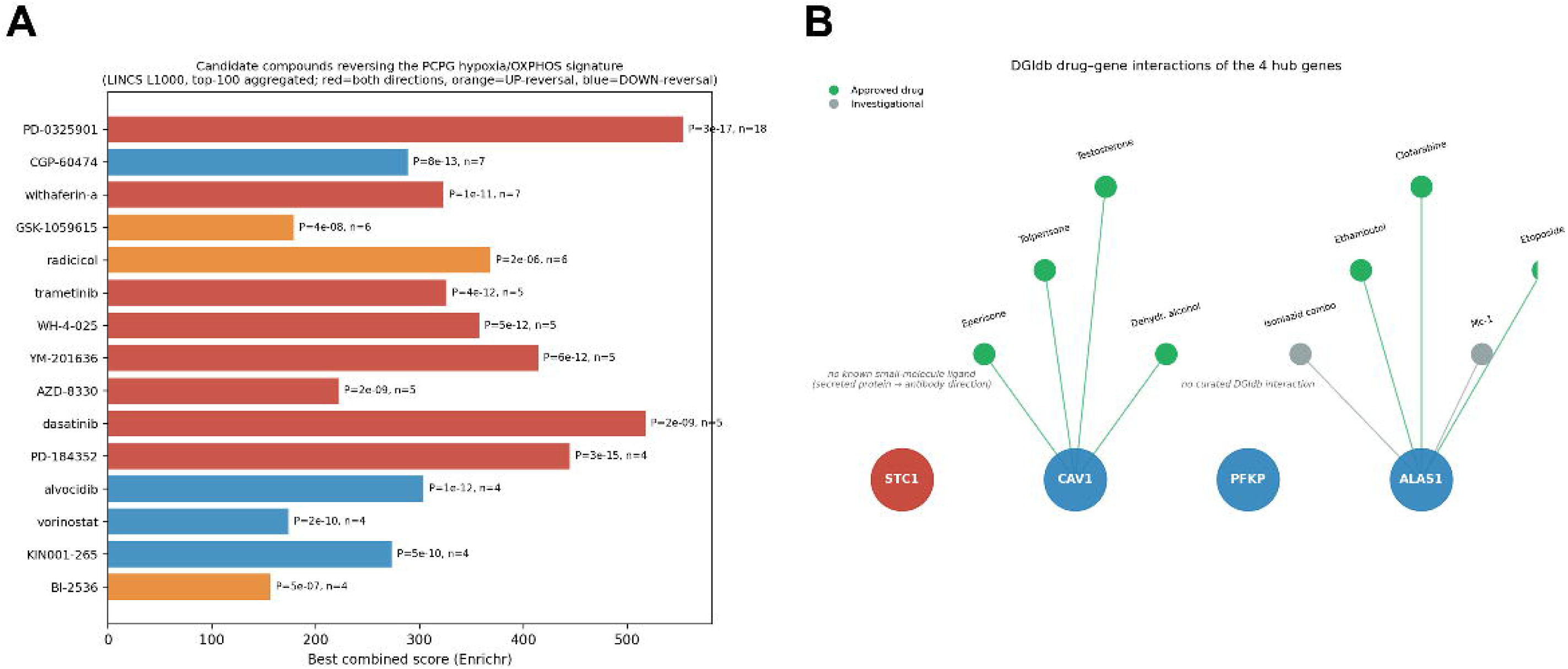
Drug repurposing analysis. (A) LINCS L1000 signature-reversal candidates aggregated across cell lines and doses; MEK inhibitors were among the top-ranked candidates, with PD-0325901 clearly leading. (B) DGIdb drug–gene interaction network for the four hub genes; no curated small-molecule ligand exists for STC1 or PFKP.

## Discussion

In this study we constructed and rigorously validated a hypoxia–OXPHOS dual-pathway diagnostic signature for pheochromocytoma and paraganglioma (PCPG) and anchored it to its cellular origins at single-nucleus resolution. Four hub genes — STC1, CAV1 and PFKP (tumor-upregulated) and ALAS1 (tumor-downregulated) — discriminated tumors from normal adrenal medulla with a cross-validated AUC of 0.992 and, more importantly, retained an AUC of 0.982 in an external cross-platform cohort under a training-frozen threshold, supported by nested cross-validation (0.980) and permutation testing (P = 5.0×10□□). The biological validity of the signature was confirmed in independent genotype-stratified (GSE249273), protein- and transcript-baseline (Human Protein Atlas) and single-nucleus (185,054 nuclei from 38 samples: 36 PCPG tumors and 2 normal adrenal medulla) layers, and was further corroborated for subtype directionality in the 735-sample bulk compendium, which includes the discovery cohorts and was therefore not counted as independent validation. To our knowledge, this is the first study to implicate STC1 as a pseudohypoxia-induced secreted biomarker in this tumor entity.

### STC1 as a pseudohypoxia-induced secreted biomarker

At the center of the signature stands stanniocalcin-1 (STC1). STC1 is a secreted glycoprotein and a direct transcriptional target of HIF-1, with a functionally characterized hypoxia-responsive element in its promoter ^22–23^. Several independent lines of evidence in our study converge on its induction by the pseudohypoxic program of cluster-1 PCPG. STC1 was upregulated in tumors versus normal medulla in both discovery cohorts, and was specifically overexpressed in the SDHx- and VHL-driven subtypes of the 735-sample Zethoven compendium (logFC up to +1.77) while being downregulated in kinase-signaling subtypes. It was also significantly higher in EPAS1/VHL/SDHx/SLC25A11-mutated than in RET/NF1/MAX-mutated paragangliomas, and it tracked the consensus pseudohypoxic subtype in TCGA (P = 1.0×10⁻¹³). Conversely, STC1 was essentially absent from normal adrenal medulla at the transcript level (0.0 nCPM), with cortical IHC low/not detected with two independent antibodies (medulla-specific IHC unavailable), indicating a de novo induction rather than an amplification of a basal medullary program.

Single-nucleus RNA-seq refined this picture in two important ways. First, STC1 was not uniformly tumor-cell-autonomous: the highest average expression occurred in tumor endothelial cells, with a second prominent source in a discrete subset of chromaffin tumor cells. This dual parenchyma–vasculature origin is biologically coherent, because pseudohypoxic PCPG are defined by HIF stabilization and neoangiogenesis ^21^, and endothelial HIF signaling is a well-established driver of angiogenic remodeling^50^. Second, chromaffin-cell STC1 expression was strongly genotype-dependent: nuclei from SDHB-mutated tumors expressed significantly more STC1 than those from other genotypes (P = 5.0×10 ³). Notably, of the six non-SDHB tumors with the highest chromaffin STC1, four carried other pseudohypoxic drivers (VHL in two tumors, SDHA and FH), one carried a UBTF–MAML3 fusion (Wnt-altered cluster) and one was NF1-mutated (Supplementary Table S10), suggesting that STC1 largely tracks the pseudohypoxic state rather than any single driver gene — the behavior expected of a HIF-target effector, although causality remains inferential.

Current biochemical diagnosis of PCPG relies on plasma or urinary metanephrines, which report catecholamine secretion but do not inform molecular subtype or metastatic risk ^2^. A secreted, pseudohypoxia-induced protein with negligible expression in the normal gland is an attractive candidate for a complementary blood-based assay: STC1 has precedent as a serum biomarker in other malignancies ^26,51–52^, and hypoxia-induced STC1 has been linked to metastatic behavior in clear-cell renal cell carcinoma, another VHL-driven tumor ^24^. Prospective measurement of serum STC1 alongside metanephrines could therefore add subtype and possibly risk stratification to the biochemical work-up of PCPG — a hypothesis directly testable in an endocrine clinic cohort.

### Pathway-based subtypes, genotype validation and immune microenvironment

Consensus clustering on the dual-pathway genes partitioned TCGA-PCPG into a pseudohypoxic-like subtype (C1) with high hypoxia and suppressed OXPHOS scores and a kinase-like subtype (C2), recapitulating the mutation-defined taxonomy of the TCGA ^15^ from a purely pathway-level signature. Subtype identity was further confirmed by an annotation layer never used for clustering: 87% of genotyped C1 tumors carried pseudohypoxic driver mutations versus 5% of C2 tumors (P = 1.4×10□¹□). This is practically relevant because pathway scores are measurable from any transcriptomic platform without requiring mutation calling. The diagnostic and subtype axes also converge: in TCGA, the four-gene diagnostic score discriminated the C1/C2 partition with an AUC of 0.886, and STC1 alone approached this performance (AUC = 0.840), indicating that the score is dominated by STC1 and that both axes reflect the same pseudohypoxic biology (Supplementary Table S9; note that the hub genes are members of the clustering gene set, so this concordance is descriptive rather than independent). By contrast, the GDC ‘malignant’ annotation showed no significant association with either subtype or driver genotype in this cohort, and the signature score could not discriminate it (AUC = 0.52) — we therefore report it as an unreliable metastasis proxy rather than over-interpreting a marginal association.

The immune deconvolution results add a microenvironmental dimension: the pseudohypoxic subtype showed plasmacytoid dendritic cell enrichment with reduced regulatory T cells and activated dendritic cells, consistent with reports of abundant macrophages and sparse lymphocytes in PCPG ^21,53^. We caution, however, that hub-gene–immune correlations were modest (|r| ≤ 0.24), and our single-nucleus data indicate that part of the bulk-tissue signal attributed to individual genes is compositional: SDC2 — the gene we excluded for cross-cohort direction discordance — was expressed predominantly by macrophages and fibroblasts rather than tumor cells in snRNA-seq, rationalizing its unstable bulk behavior across cohorts with different stromal content. This distinction — rarely made explicit in purely bulk-based signature studies — is a direct consequence of the single-cell validation layer.

### Therapeutic nomination

Signature-reversal analysis converged on MEK inhibition (PD-0325901, trametinib, PD-184352, AZD-8330), supported by dasatinib and vorinostat. Although PCPG is not classically considered a MAPK-driven tumor, preclinical work has demonstrated antitumor activity of MAPK pathway inhibition in paraganglioma models ^54^, and SDHB-deficient tumors show collateral dependencies on MAPK/mTOR signaling ^55^. Targeting the pseudohypoxic program itself is also clinically plausible: the HIF-2α inhibitor belzutifan is established in von Hippel–Lindau disease-associated neoplasms^56^ and has shown clinical activity in advanced PCPG^57^. Trametinib is an approved, orally available agent with a known safety profile, making it a realistic repurposing candidate for metastatic pseudohypoxic PCPG, for which systemic options remain limited to radionuclide therapy and cytotoxic chemotherapy^58–59^. The absence of known small-molecule ligands for STC1 (DGIdb) instead supports antibody-based targeting or ligand-level neutralization strategies, as pursued for other secreted oncoproteins.

### Comparison with previous work

Many published transcriptomic signatures in neuroendocrine tumors rely primarily on a single discovery cohort ^60^. We deliberately designed the present workflow so that every key claim is supported by at least two data layers and, with the exception of the diagnostic-performance estimate (whose external cohort contributed to candidate-pool definition), by at least one resource fully independent of the discovery analysis: cross-platform diagnostic validation (GSE19422; not fully independent, having contributed to candidate-pool definition), subtype-resolved corroboration at scale (735-sample compendium that includes the discovery cohorts), genotype-resolved validation (GSE249273), protein-level baseline (HPA), and cellular resolution (snRNA-seq). The consistent behavior of the hub genes across these layers argues that the signature captures a robust biological axis rather than cohort-specific noise.

### Limitations

Several limitations should be acknowledged. First, all analyses are retrospective and based on public data; the diagnostic performance estimates derive from cohorts with relatively few normal medulla samples (8 and 6), and the normal group in GSE19422 precluded reverse-direction training. Second, two dual-pathway genes (SDC2, LDHA) showed opposite cross-cohort directions, most plausibly because the two discovery cohorts used different normal comparators (microdissected medulla vs whole adrenal); although we excluded them from the signature and demonstrated the impact of this filter (external AUC 0.982 vs 0.827), platform-specific comparator effects cannot be fully excluded for the retained genes. Third, metastatic annotation in TCGA-PCPG proved unreliable: neither subtype, driver genotype, nor the signature score was associated with it, so metastatic propensity could not be assessed in this cohort and awaits cohorts with curated metastatic follow-up. Fourth, PFKP is broadly expressed, and its contribution is statistical rather than cell-type-specific. Fifth, only two normal adrenal medulla samples were available in the snRNA-seq data, precluding a powered tumor-versus-normal single-cell comparison; the STC1 normal baseline therefore rests mainly on HPA data, whose adrenal IHC covers cortical cells only. Relatedly, 9 of the 11 SDHB-mutated tumors in the snRNA-seq cohort derived from a single study (Flynn et al.), so genotype and study batch are partially confounded; the two Zethoven-cohort SDHB-mutated tumors (E019, E196) likewise showed elevated chromaffin STC1, partially offsetting this concern, and metastatic status is entangled with genotype in this cohort, precluding an independent metastasis-associated single-cell analysis. Sixth, hub–immune correlations were modest, were derived from a single enrichment-based deconvolution approach (ssGSEA with the Bindea immune-cell panel), and do not support causal claims. Finally, experimental validation is pending (the concrete validation plan is laid out in the Conclusions).

### Conclusions

A four-gene hypoxia–OXPHOS signature (STC1, CAV1, PFKP, ALAS1) robustly discriminates PCPG from normal adrenal medulla across platforms, and pathway-based consensus subtypes are corroborated by driver genotype and display distinct immune microenvironments. STC1 is induced by pseudohypoxic signaling in both tumor chromaffin cells and tumor endothelium, is nearly absent from the normal gland at the transcript level, and is secreted — qualities that nominate it as a blood-based biomarker candidate for subtype-aware PCPG management. MEK inhibition emerges as a testable repurposing strategy for the pseudohypoxic subtype. These hypotheses are testable in prospective clinical cohorts; as the immediate validation step, we propose pre-operative serum STC1 ELISA alongside metanephrines, followed by STC1 immunohistochemistry on PCPG tissue microarrays. The proposed mechanistic and translational model is summarized in Figure 8.

**Figure 8.**
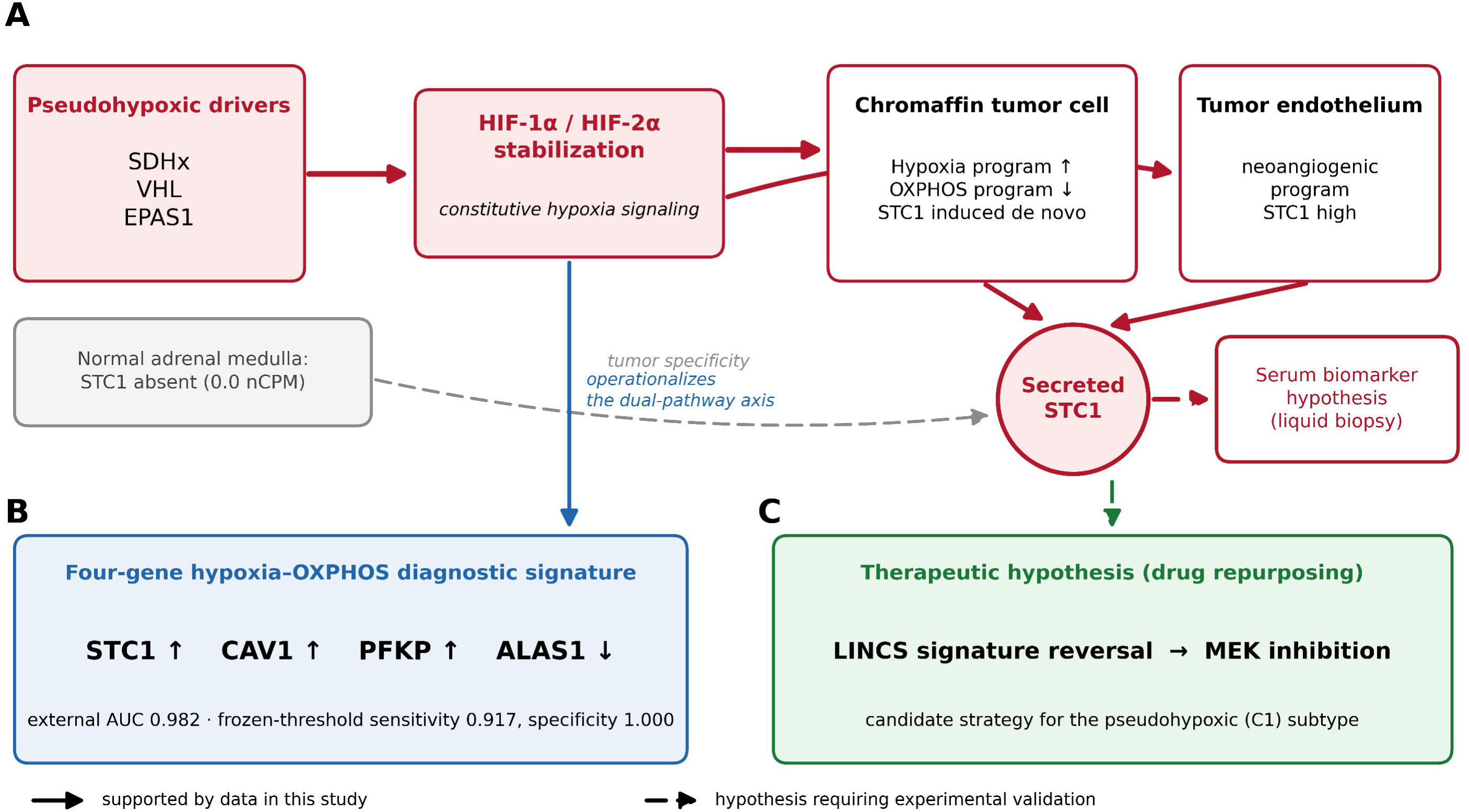
Proposed mechanistic and translational model. (A) Pseudohypoxic driver alterations (SDHx, VHL, EPAS1) stabilize HIF-1α/HIF-2α, which activates the hypoxia program and suppresses the OXPHOS program in chromaffin tumor cells and induces STC1 in both chromaffin tumor cells and tumor endothelium. STC1 is essentially absent from the normal adrenal medulla (0.0 nCPM), providing tumor specificity, and its secreted nature nominates it as a serum (liquid-biopsy) biomarker candidate. (B) The four-gene hypoxia– OXPHOS signature (STC1, CAV1 and PFKP upregulated; ALAS1 downregulated) operationalizes this dual-pathway axis for diagnosis (external AUC 0.982). (C) LINCS signature-reversal analysis nominates MEK inhibition as a candidate repurposing strategy for the pseudohypoxic (C1) subtype. Solid arrows indicate relationships supported by data in this study; dashed arrows indicate hypotheses requiring experimental validation.

## Author contribution statement

D.C. and H.Y. conceived and designed the study. D.C. and X.-Y.M. performed the bioinformatic analyses. Y.K. curated the data and validated the results. Y.B. contributed to the drug-repurposing analysis and critically revised the manuscript. D.C. drafted the manuscript. H.Y. supervised the study and revised the manuscript. All authors read and approved the final manuscript.

## Data availability statement

All datasets analyzed in this study are publicly available: GSE39716, GSE19422, and GSE249273 from the Gene Expression Omnibus (GEO: GSE39716, https://www.ncbi.nlm.nih.gov/geo/); TCGA-PCPG from UCSC Xena; the Zethoven et al. cohort data from the supplementary materials of the original publication (Nat Commun 2022); and the single-nucleus RNA-seq data (Zethoven et al. 2022; Flynn et al. 2025) from the figshare data package “PPGL snRNA (Zethoven/Flynn) HG38” (https://doi.org/10.6084/m9.figshare.30597341; available under CC BY 4.0). All analysis code is available from the corresponding author upon reasonable request.

## Ethics statement

Ethics approval was not required for this study, which is based exclusively on the analysis of publicly available, de-identified datasets; no human participants, animals, or identifiable individual data were involved.

## Use of artificial intelligence

During the preparation of this work, the authors used AI-assisted tools for bioinformatic analysis support and language polishing. The authors reviewed, verified and edited all content and take full responsibility for the integrity and accuracy of the manuscript.

---

**Supplementary Figure S1.** Per-sample metabolic state composition of chromaffin nuclei in the 38-sample snRNA-seq cohort. Per-nucleus Hallmark Hypoxia and OXPHOS module scores were computed and each nucleus was assigned to one of four states (Hypoxic, OXPHOS, Dual-high, Intermediate); stacked bars show the fraction of chromaffin nuclei per sample, grouped by driver class (kinase-signaling and other drivers, left; pseudohypoxic drivers, middle; normal adrenal medulla, right). Sample E235 is annotated per Zethoven et al. Supplementary Data 1 (TMEM127), as in Supplementary Table S10.

