## Supplementary figures and images for "Hypoxia–OXPHOS four-gene signature and STC1 in pheochromocytoma and paraganglioma"

### Supplementary Figure S1

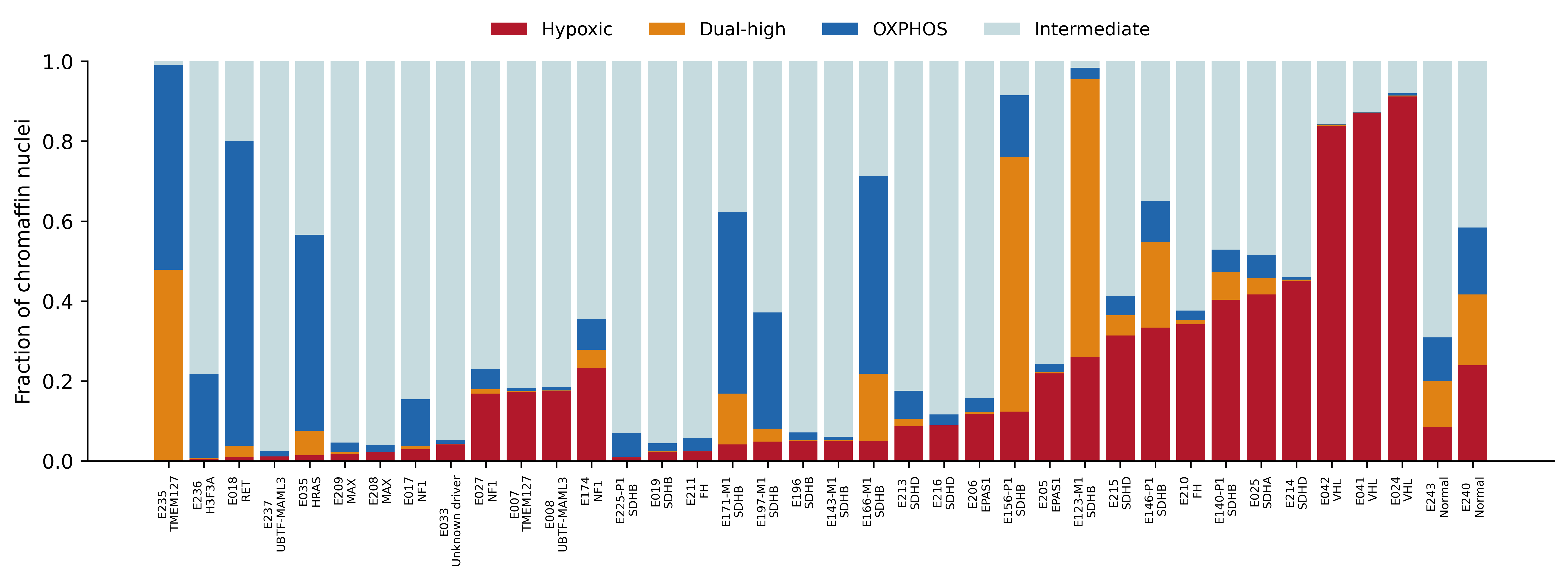
